# Calibration, not accuracy, is what makes routine malaria surveillance actionable: a conformal, explainable framework at Local Government Area scale in Nigeria

**DOI:** 10.64898/2026.12.19.26370967

**Authors:** Jesse Jeremiah Tanimu, Abbas Bolaji Adigun, Jessica Onyinyechi Egwom

## Abstract

Malaria remains a leading cause of illness and death globally, and Nigeria carries the highest national burden, yet routine sub-national surveillance data are seldom converted into calibrated, anticipatory information for control. We developed and retrospectively evaluated a calibrated, explainable machine-learning early-warning framework for Ogun State, Nigeria, using a balanced monthly panel of confirmed malaria cases from the District Health Information System 2 across 20 Local Government Areas for January 2014 to December 2020, combined with satellite-derived environmental covariates: vegetation indices, land-surface temperature, rainfall, topographic wetness, surface-water occurrence and night-time lights. A gradient-boosted regression-tree model combining contemporaneous environmental covariates with lagged incidence terms produced monthly short-lead estimates under rolling-origin validation (R² = 0.48 across the full panel; 0.58 excluding the COVID-19-affected months of 2020). Benchmarked against a well-specified per-area autoregressive integrated moving average model on identical held-out targets, it showed no statistically significant point-accuracy advantage (mean absolute percentage error 22.1% versus 21.1%; Diebold–Mariano p > 0.31 under absolute- and squared-error loss). Naive residual-based prediction intervals were overconfident (61.3% empirical coverage at the 95% nominal level); a time-aware split-conformal procedure restored near-nominal coverage (93.2%) and produced threshold-exceedance probabilities with a Brier skill score of 0.29 over a per-area seasonal climatology, supporting watch, warning and alert tiers. An environment-only model interpreted with Shapley additive explanations, cross-checked against generalised additive model smooth terms and a negative-binomial count model, recovered biologically plausible non-linear associations; across Ogun and three further state-level series spanning three ecological zones the vegetation–malaria relationship was consistent (pairwise shape correlation r = 0.66–0.94) whereas rainfall and temperature responses were zone-specific. Leave-one-area-out validation indicated the model could not predict an unseen area’s baseline incidence. The contribution is not point accuracy but calibrated probabilistic alerting, explainable environmental associations and decision-support outputs from routine data, requiring local recalibration and prospective evaluation before operational use.

## Introduction

Despite sustained malaria control efforts, transmission remains persistent in many parts of sub-Saharan Africa which continues to account for the majority of global malaria cases and deaths. Nigeria accounts for the largest share of malaria cases and deaths worldwide which makes it the major contributor to the continuing malaria burden in West Africa [1]. Malaria transmission is common across Nigeria’s diverse ecological zones, although levels of intensity vary according to climatic conditions, vector ecology, and environmental factors [2,3]. Nigeria’s malaria control efforts have been guided by successive National Malaria Strategic Plans, which have expanded interventions such as insecticide-treated nets (ITNs), seasonal malaria chemoprevention in eligible areas, and access to diagnosis and treatment services. Nevertheless, malaria transmission persists in several regions, with differences in environmental conditions, healthcare access, intervention coverage, and implementation capacity influencing progress toward elimination [4]. Anticipating where and when malaria risk may increase is therefore important for local control; estimates produced at Local Government Area (LGA) or similarly local scales can help health teams direct limited resources to the areas most likely to need them.

Environmental conditions play an important role in malaria transmission. Rainfall can create standing water where mosquitoes breed, temperature affects mosquito survival and the parasite’s development time, and vegetation, surface water, terrain, and land-cover conditions shape vector habitats and human exposure [5–7]. Satellite-derived variables have therefore become central to malaria risk mapping, stratification, and early-warning studies because they provide repeated, spatially continuous environmental measurements where ground observations are sparse [7–11]. Turning environmental data into useful malaria warnings, however, requires more than a model that predicts cases. Recent studies have used machine-learning methods, especially gradient-boosting models, to estimate malaria risk from environmental covariates and routine surveillance data [12–17]. Two recent West African early-warning systems are the closest precedents to the present work. Gbaguidi et al. [17] built a district-level outbreak-warning application for northern Benin from climate variables and a support-vector model, but evaluated it with random rather than temporally ordered data splits, which estimate interpolation skill rather than the operational forecasting condition and can be optimistic for non-stationary series [18,19]; used a simple linear slope–intercept adjustment rather than probabilistic calibration; and reported no formal comparison with a classical time-series baseline. Harvey et al. [16], by contrast, developed a temporally validated facility-level system for Burkina Faso with calibrated predictive intervals and a precision–recall-validated tiered alert, but the model was essentially autoregressive on case history with rainfall as the only retained environmental predictor; it did not interpret environmental response shapes, did not benchmark against a classical forecaster such as the autoregressive integrated moving average (ARIMA) model, and did not assess spatial transfer to unseen units. The present study is designed to address the axes these systems leave open: explicit, cross-checked interpretation of environmental response shapes, formal benchmarking against classical models, and an assessment of spatial transferability. Related malaria-diagnosis work in Nigeria has also shown the growing use of explainable AI to make malaria-related predictions more transparent to health users [20]. Yet many applied studies still rely on random cross-validation [21,22], report point accuracy without a strong classical time-series benchmark, or present feature importance without checking whether model explanations correspond to plausible ecological response shapes.

These gaps matter most where outputs are intended to inform action. For a public-health user, a probabilistic alert is useful only if its stated probability is reliable: an uncalibrated model that reports near-certainty for routine months, or that under-covers its prediction intervals, provides no defensible basis for prioritising scarce resources [23–25]. Interpretability is equally consequential, because programme staff are unlikely to act on an opaque score, whereas an alert accompanied by its leading environmental associations is easier to understand, scrutinise, communicate, and trust [26–28]. Calibrated probabilistic alerting and explainable response analysis are therefore prerequisites for decision support rather than refinements of a forecasting model, and they are the properties this work foregrounds.

We therefore developed and retrospectively evaluated a calibrated, explainable machine-learning early-warning framework for Ogun State, Nigeria, at LGA scale, using monthly confirmed malaria cases from the District Health Information System 2 (DHIS2) for 2014–2020 combined with Earth-observation environmental covariates obtained through Google Earth Engine, and asked not only how accurately malaria can be anticipated, but whether the outputs can be calibrated, interpreted, and translated into decision support. This study makes three principal contributions. First, we develop a temporally validated early-warning framework integrating routine DHIS2 surveillance with Earth-observation covariates, and benchmark it transparently against ARIMA, establishing point-accuracy comparability with established classical methods. Second, we apply a time-aware conformal calibration procedure to produce threshold-exceedance probabilities with near-nominal coverage and demonstrable skill over a seasonal climatology, translating estimates into calibrated watch/warning/alert tiers. Third, we use SHapley Additive exPlanations (SHAP) analysis, cross-checked against generalised additive model (GAM) smooth terms, to characterise non-linear environmental response shapes, and compare these shapes — rather than variable-importance rankings alone — across four areas spanning three ecological zones, showing that the vegetation–malaria relationship is broadly consistent while rainfall and temperature responses are zone-specific. Recent work has shown that temporally validated, calibrated malaria early-warning systems with tiered alerts are achievable [16]; the present contribution is their combination, within a single sub-national framework on routine surveillance data, with interpretation of environmental response shapes, formal benchmarking against classical models, and an explicit assessment of spatial transfer, which the closest prior systems [16,17] do not jointly provide. To our knowledge, this combination is novel for routine sub-national malaria early warning in this setting.

## Materials and methods

### Study setting and period

The study focused on Ogun State in south-western Nigeria, a predominantly humid-forest and derived-savanna zone where malaria transmission is perennial (Fig 1). Ogun State consists of 20 Local Government Areas (LGAs), the administrative level at which malaria control is planned and resourced in Nigeria, which defines the spatial unit of analysis throughout. We assembled a balanced monthly panel covering January 2014 to December 2020, comprising 84 monthly observations for each of the 20 LGAs (1,680 LGA-months in total). This period was chosen because confirmed malaria cases were reported consistently in DHIS2 and matching satellite-derived environmental data were available throughout. It also includes substantial year-to-year variation in climatic conditions and captures the onset of the COVID-19 pandemic in early 2020, which may have influenced healthcare utilisation and case reporting and was accounted for in the analysis.

**Fig 1.**
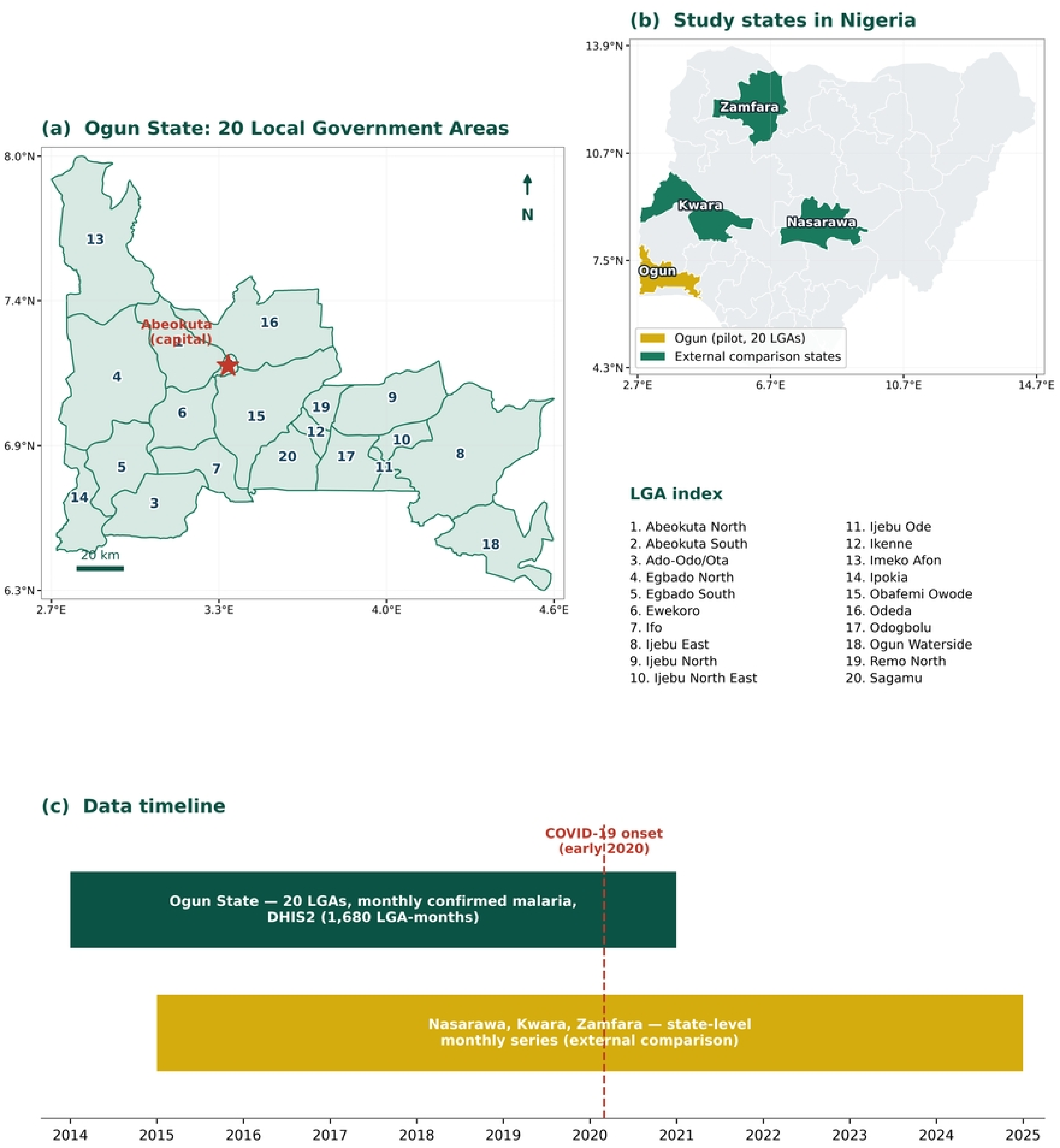
Study area, LGA structure, and data timeline. (a) Ogun State’s 20 LGAs with the numbered LGA index; (b) location of Ogun and the three cross-area comparison states (Nasarawa, Kwara, Zamfara) in Nigeria; (c) timeline of the 2014–2020 Ogun panel and the 2015–2024 state-level series. Coordinates are geographic (EPSG:4326); LGA numbers in this and all subsequent maps follow the index in panel (a).

To evaluate whether the environmental drivers identified in Ogun were consistent in other settings, we assembled monthly state-level malaria series for Nasarawa and Kwara (North-Central) and Zamfara (North-West) covering 2015–2024. These states represent different malaria transmission intensities and environmental conditions. Because comparable LGA-level data were unavailable, the assessment outside Ogun was conducted at the state level rather than the LGA level.

### Malaria case data, incidence, and data quality

Confirmed uncomplicated malaria counts were recorded by Local Government Area (LGA) and age group (under-five and five-and-over) in the routine DHIS2 system [29–31] and exported as annual workbooks, one per year for 2014–2020. These were parsed into a single long-format table keyed by LGA, year, and month, and a year–month date index was constructed for each record; the two age strata were summed to give total monthly confirmed uncomplicated cases per LGA. Laboratory- or RDT-confirmed cases were used as the outcome in preference to clinically diagnosed or fever totals, which are more sensitive to changes in clinical case definition over time.

LGA names recorded in the case workbooks were harmonised against the national administrative-level-2 boundary dataset used for spatial extraction (‘Earth-observation covariates’) through a fixed name-correction table, with all 20 Ogun LGAs confirmed matched. A complete, balanced panel was then constructed as the grid of 20 LGAs × 84 months (January 2014–December 2020; 1,680 expected LGA-months; Table 1). Observed records were placed onto this grid, and LGA-months without a record were retained as missing rather than imputed or set to zero. No LGA-month recorded a genuine zero confirmed-case count, so missingness reflected non-reporting rather than a true absence of cases, and the two were not conflated; nineteen LGA-months (1.1%) were missing and remained missing through modelling. Because the analytic panel was constructed as a complete LGA-by-month grid, duplicate LGA-months could not arise by construction.

**Table 1.** Data-flow from raw routine records to the modelling dataset (Ogun pilot, 2014–2020).

| **Stage** | **Processing step** | **Output** | **LGA-months** |
|---|---|---|---|
| 1. Raw case data | Parse 7 annual DHIS2 workbooks; extract LGA, age strata, month | Long-format case records | — |
| 2. Outcome | Build year–month index; sum under-5 + 5+ confirmed strata | Monthly confirmed totals per LGA | — |
| 3. LGA harmonisation | Reconcile names to admin-2 polygons via fixed table (20/20 matched) | Boundary-matched records | — |
| 4. Panel grid | Build complete 20×84 grid; place records | Balanced panel | 1,680 expected |
| 5. Missing vs zero | Retain absent months as missing; no zero-fill (0 true zeros) | Panel with explicit missings | 19 missing retained |
| 6. Denominator | Project population at 3.3%/yr; cases ÷ population × 1,000 | Incidence per 1,000 | 1,661 observed |
| 7. EO extraction | Per-LGA-month spatial mean (500 m); composite/mask; impute cloud gaps | Environmental covariates | 1,680 |
| 8. Feature engineering | Lags (1–3 mo), anomalies, 3-mo rainfall, seasonal, AR terms | Feature matrix | 1,680 (lags reduce usable n) |
| 9. Modelling dataset | Drop rows lacking required lags; split into env-only / env+AR tracks | Analysis-ready dataset | two tracks |

#### Population denominators and incidence

Local Government Area population denominators were projected to each study year from baseline LGA population estimates using a constant annual growth-rate assumption, following the standard national approach of projecting the 2006 Population and Housing Census forward at the inter-censal growth rate [32,33]. For Ogun State, we used the state projection rate of 3.3% per year, consistent with National Population Commission (NPC) and National Bureau of Statistics (NBS) state projections [32]. Summed across the 20 LGAs, the denominators reproduced the official NBS state projection to within 0.5% in every overlapping year (2014–2016), confirming that the LGA figures are a valid disaggregation of the authoritative state total. Denominators were updated annually, so malaria incidence was calculated against a growing population over the 2014–2020 study period, as confirmed uncomplicated cases divided by the LGA population multiplied by 1,000. Because the same state-level growth rate was applied uniformly to all 20 LGAs, the denominators do not capture differential population growth, migration, or urban expansion within Ogun State, a limitation relevant both to incidence estimation and to comparisons of baseline incidence between LGAs. The same constraint has led other LGA-level analyses of routine Nigerian malaria data to substitute testing volume for population as the exposure where reliable LGA denominators were unavailable [34].

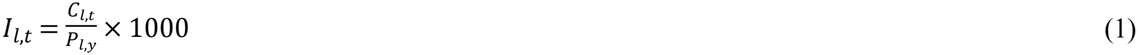

where I_l,t_ is confirmed uncomplicated malaria incidence in LGA l and month t, C I_l,t_ the confirmed case count, P_l,y_ the projected population for the corresponding year y, and 1,000 expresses incidence per 1,000 population.

#### Data-quality assessment

Since routine surveillance systems can contain reporting errors and missing records, we assessed data quality before modelling [35–37], examining reporting completeness by year and LGA and checking that confirmed-case values were integer-valued, as expected for routinely reported counts.

#### Consistency and structural-break checks

Records in which confirmed cases exceeded reported fever cases for the same stratum were examined; this pattern is a recognised consequence of fever screening and laboratory/RDT confirmation being recorded in separate registers within routine HMIS, rather than evidence that the confirmed counts are invalid, so such records were retained and the main analyses repeated with them excluded. A cumulative-sum (CUSUM) analysis of the aggregate monthly reporting series was interpreted against the documented DHIS2 reporting timeline rather than as an isolated data fault requiring exclusion of a period; the COVID-19-affected months of 2020 were addressed through a sensitivity analysis of forecast skill (‘Validation design and leakage control’).

### Earth-observation covariates

Environmental covariates were extracted in Google Earth Engine and summarised to each of the 20 Ogun LGA polygons for every month of the study period (Table 2). LGA boundaries were taken from the national administrative-level-2 shapefile and reprojected to geographic coordinates (EPSG:4326); for each month, an image stack of all covariates was reduced over the LGA polygons using the spatial-mean reducer (reduceRegions, 500 m nominal scale). Vegetation indices used Landsat 8 Collection-2 Level-2 surface reflectance, composited within a ±23-day window around each calendar month after masking cloud and cloud-shadow pixels via the QA_PIXEL band (bits 3 and 4) and applying the standard surface-reflectance scaling; the normalised difference vegetation index (NDVI) was computed as (SR_B5−SR_B4)/(SR_B5+SR_B4) and the normalised difference water index (NDWI) as (SR_B3−SR_B5)/(SR_B3+SR_B5). Daytime and night-time land-surface temperature and their diurnal difference came from the Moderate Resolution Imaging Spectroradiometer (MODIS; MOD11A2, calendar-month mean, converted to degrees Celsius); monthly rainfall from the calendar-month sum of Climate Hazards Group InfraRed Precipitation with Station data (CHIRPS) daily precipitation; elevation and slope from the Shuttle Radar Topography Mission (SRTM) digital elevation model; surface-water occurrence from the Joint Research Centre (JRC) Global Surface Water dataset (non-water land set to zero per cent occurrence); and night-time light radiance from the monthly Visible Infrared Imaging Radiometer Suite (VIIRS) day/night band [38]. The topographic wetness index (TWI) was implemented as an inverse-slope approximation, ln(1/tan β) with tan β floored at 0.001, rather than a fully flow-routed index, and should be read as a slope-driven relative wetness proxy.

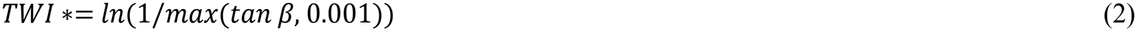

**Table 2.** Earth-observation data sources, environmental covariates, derived features, LGA aggregation, and rationale. Resolutions are nominal product values; exact product collections and versions are listed in S3 Table.

| **Covariate** | **Data product / source** | **Spatial resolution** | **Temporal resolution** | **Derived feature(s)** | **LGA aggregation** | **Biological / public-health rationale** |
|---|---|---|---|---|---|---|
| NDVI (vegetation) | Landsat 8 surface reflectance (via Google Earth Engine) [8–10,41] | Nominal ~30 m | ~16-day; monthly composite | 1–3-month lags; anomaly | Spatial mean per LGA-month | Vegetation greenness as a proxy for larval habitat suitability |
| Land-surface temperature (day, night, range) | MODIS LST [42] | Nominal ~1 km | Daily; monthly aggregate | Lags; diurnal range; anomaly | Spatial mean per LGA-month | Temperature governs mosquito survival and parasite development |
| Rainfall | CHIRPS [43] | Nominal ~0.05° (~5 km) | Daily; monthly sum | 1–3-month lags; 3-month cumulative; anomaly | Spatial mean per LGA-month | Rainfall creates and sustains breeding sites |
| Topographic wetness index | Derived from SRTM elevation [6,44] | Nominal ~30 m | Static | Between-LGA contrast | Spatial mean per LGA | Indexes water accumulation and habitat suitability |
| Surface-water occurrence | JRC Global Surface Water [45,46] | Nominal ~30 m | Multi-year occurrence | Between-LGA contrast | Spatial mean per LGA | Persistent surface water indicates breeding habitat |
| Elevation | SRTM [44] | Nominal ~30 m | Static | Static covariate | Spatial mean per LGA | Elevation shapes temperature and drainage |
| Night-time lights | VIIRS day/night band [47,48] | Nominal ~500 m | Monthly | Contemporaneous | Spatial mean per LGA-month | Proxy for urbanisation and related socioeconomic/health-system differences |
| Seasonal / temporal terms | Derived (calendar) | — | Monthly | month sin/cos; centred year | — | Encodes seasonality and slow trend |

where β is the SRTM-derived local slope and tan β is floored at 0.001 to avoid undefined values on flat terrain. This is a slope-driven wetness proxy, not a fully flow-routed topographic wetness index.

#### Missing environmental observations

Missing environmental observations caused by cloud contamination and unavailable satellite scenes were imputed using a temporal approach. Cloud-related gaps are common in optical remote sensing time series, and gap-filling methods are often required when generating continuous environmental datasets [39,40]. For LGA-month combinations without a valid observation, missing values were replaced using the median value from the same LGA and calendar month. Any remaining missing values were filled using the corresponding LGA mean. Night-time land-surface temperature observations were screened for implausible values, with temperatures below 10 °C replaced by the median value for the corresponding LGA-month. A separate quality-control step was used to distinguish isolated missing observations from spatial matching errors that could incorrectly exclude an entire LGA. Static variables, including elevation, slope, surface-water occurrence, and the wetness index, were calculated once and reused across months, whereas dynamic environmental variables were updated monthly and incorporated with temporal lags as described in ‘Feature construction and short-lead prediction target’.

### Feature construction and short-lead prediction target

The prediction target was monthly confirmed malaria incidence per 1,000 population for a given LGA and target month. Each LGA-month observation included environmental and temporal predictor variables. These comprised environmental conditions in the target month, lagged values from the previous one to three months (computed within each LGA, so that no information crossed LGA boundaries), anomaly variables relative to each LGA’s historical pattern, cumulative rainfall over the previous three months, and seasonal and long-term trend indicators (sine and cosine encodings of calendar month, and a year term centred on 2017 to accommodate slow secular trend). Formal definitions of the lag, cumulative-rainfall, and seasonal-encoding terms are given in S1 Text. The operational (Track 2) model described below additionally included two lagged incidence variables: malaria incidence in the previous month (t−1) and in the same month of the previous year (t−12). Because the environmental covariates are contemporaneous with the target month rather than strictly preceding it, we describe the task as monthly short-lead early warning, evaluated retrospectively, rather than as strict one-month-ahead forecasting: the autoregressive incidence inputs precede the target month, while the environmental inputs are concurrent with it. In a prospective setting, Earth-observation covariates for a target month typically become available before that month’s confirmed-case counts, which are subject to reporting lags; a prospective implementation would nonetheless require environmental inputs and anomaly baselines to be fixed before the target month’s outcome is known (‘Validation design and leakage control’). Environmental anomalies were computed as standardised departures from each LGA’s own calendar-month baseline:

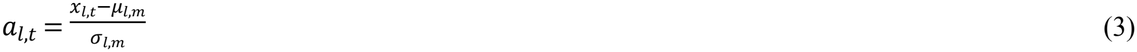

where *a_l_*_,*t*_ is the standardised anomaly of covariate x, and *μ_l_*_,*m*_ and *σ_l_*_,*m*_ are the mean and standard deviation of x for LGA l in calendar month m, computed over the study panel. This baseline is retrospective; a fixed historical baseline would be required for fully prospective deployment.

### Modelling strategy: interpretation (Track 1) and operational (Track 2) models

We separated two questions often conflated in this literature: which environmental conditions are associated with malaria risk, and how well incidence can be anticipated at short lead. These require different specifications, and combining them obscures both.

#### Track 1 (environmental model)

For interpretation, we fitted a model with only environmental covariates and their derived features, without lagged incidence terms, and analysed it using explainability methods.

#### Track 2 (operational model)

For the early-warning task, environmental covariates were combined with the autoregressive incidence terms of ‘Feature construction and short-lead prediction target’; this served as the operational model and was evaluated for calibration. Feature sets for both tracks are listed in S7 Table.

The two tracks can be written compactly as follows. The operational (Track 2) forecast is

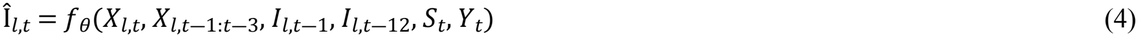

where 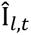 is predicted incidence, *f_θ_* the fitted gradient-boosting model, *X_l_*_,*t*_ the contemporaneous environmental covariates, *X_l_*_,*t*―1:*t*―3_ their one- to three-month lags, *I_l_*_,*t*―1_ and *I_l_*_,*t*―12_ the autoregressive incidence terms, *S_t_* the seasonal sine/cosine terms, and *Y_t_* the centred-year trend.

The interpretation (Track 1) model omits the autoregressive terms,

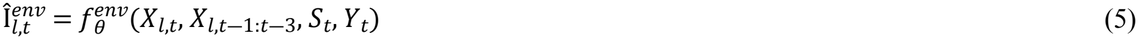

so that its predictions depend only on environmental and calendar terms; this model is used for the SHAP and GAM interpretation, since its output is attributable entirely to environmental conditions.

For both tracks we used gradient-boosted regression trees (extreme gradient boosting, XGBoost), chosen to represent non-linear responses and interactions without manual specification, and compared them against ridge regression, a random forest, LightGBM [49], and a GAM; the configuration of each learner as fitted is given in Table 3. All models used a fixed random seed. The base score was fixed and the XGBoost version constrained to 2.0.x (below 2.1) because the SHAP tree explainer used for interpretation (‘Environmental interpretation (Track 1) and cross-area comparison’) is incompatible with the array base-score format introduced in later versions. Model-class selection among the five candidate learners used the k-fold (seen-LGA) ranking as a screening step only; operational skill for the selected model is reported throughout on rolling-origin validation, and no model was selected on the basis of rolling-origin performance. Analyses were carried out in Python, with satellite processing in Google Earth Engine; software and package versions and the Google Earth Engine access date are listed in S2 Table and in the analysis code.

**Table 3.** Model configurations and validation design. Panel A gives the configuration of each candidate learner as fitted; Panel B gives the three validation schemes and the residual spatial-autocorrelation check. Software and package versions, the full five-model performance comparison, and coverage at the 80% and 90% prediction-interval levels are provided in Supporting information (S1 Table, S2 Table).

| Component | Specification | Role or question addressed |
|---|---|---|
| **Panel A. Model configuration** |  |  |
| XGBoost (selected) | 400 trees; maximum depth 4; learning rate 0.05; subsample 0.8; column subsample 0.8; minimum child weight 3; L1 regularisation 0.1; L2 regularisation 1.0; base score fixed at 0.5; version constrained to 2.0.x | Primary model for both Track 1 and Track 2 |
| LightGBM | Depth, learning rate, subsample and regularisation matched to XGBoost; minimum child samples 20 | Candidate learner |
| Random forest | 400 trees; maximum depth 12; minimum five samples per leaf; √p features per split | Candidate learner |
| Ridge regression | Standardised predictors; regularisation strength 1.0 | Candidate learner (linear reference) |
| Generalised additive model (GAM) | Spline smooth fitted per covariate | Candidate learner; also fitted independently for the interpretation cross-check |
| All models | Fixed random seed (42) | Reproducibility of stochastic fitting |
| **Panel B. Validation design** |  |  |
| Random k-fold CV | Conventional reference only; used to screen model class | Performance for already-seen LGAs (optimistic) |
| Rolling-origin | Retrain on data before each evaluated month; step = 1 month; initial training window 36 months | Operational short-lead early-warning skill |
| Leave-one-LGA-out | Withhold an entire LGA; applied to the environment-only (Track 1) model | Transfer to a never-seen administrative unit |
| Moran’s I | On model residuals (20 units) | Residual spatial structure (limited power) |

### Validation design and leakage control

Three validation schemes addressed different questions (Table 3). Rolling-origin evaluation, using an initial training window of three years (36 months) and advancing one month at a time with retraining at each origin, provided the operational estimate of short-lead skill, reflecting the deployment condition in which only data preceding a target month are available. Random k-fold cross-validation was retained only as a seen-LGA reference: it tends to yield optimistic skill estimates for temporally dependent series, for which out-of-sample evaluation is preferred when series are non-stationary [18], and for short, strongly seasonal monthly series its estimates can become biased when the fitted model does not fully capture the seasonal autoregressive structure [19]. Leave-one-LGA-out validation withheld each LGA in turn and was applied to the environment-only (Track 1) model, testing whether environmental covariates alone can anticipate incidence in an LGA not seen during training. A sensitivity analysis repeated the rolling-origin evaluation of the operational model with all twelve months of 2020, the period affected by the COVID-19 disruption to care-seeking and reporting, removed from both training and evaluation. Forecast accuracy was summarised with the mean absolute error, root-mean-square error, mean absolute percentage error, and coefficient of determination, each defined in S1 Text. The MAPE denominator was floored at a small positive constant (10⁻⁶) to avoid division instability, and no true zero-incidence months occurred.

Residual spatial autocorrelation was assessed with Moran’s I (S1 Text), computed on each LGA’s mean operational-model residual with row-standardised Queen-contiguity weights and interpreted with the limited power of 20 areal units in mind.

#### Leakage control

Lagged predictors and model-fitting steps were constructed to avoid use of future case outcomes: rolling-origin retraining used only data preceding each evaluated month, and lagged incidence terms used past months only. Environmental anomaly terms were computed relative to a per-LGA, per-calendar-month climatology estimated over the study panel and are therefore treated as retrospective covariates within the retrospective validation design; a prospective implementation would require anomalies to be computed from a fixed historical baseline, or from data available before the forecast origin. We note this explicitly as part of the retrospective framing (see Limitations and future work).

#### Retrospective forecast maps

To illustrate anticipatory skill spatially, one-month-ahead forecast maps were produced for selected historical target months by the same rolling-origin procedure. For each target month the operational model was retrained, with unchanged hyperparameters, on data preceding that month only; the environmental anomaly baselines were recomputed from pre-target data, so the retrospective-baseline caveat above does not apply to these maps; the conformal calibration pool comprised out-of-sample errors from strictly earlier months; and the high-risk threshold was fixed at 6.9 per 1,000. Target months were sampled at the July transmission peak and the November secondary rise of 2018–2020, identified from the seasonal profile of the panel, and all retrospective maps share a common colour scale. For one month (July 2018), the forecast was compared with the incidence subsequently observed, summarised by rank correlation and by agreement in classification against the high-risk threshold. A truncation check, in which a target month was re-forecast with all later data removed from the input panel, returned identical forecasts and exceedance probabilities. The December 2020 map presented with the example alert output differs in construction: it is produced by the model fitted to the full 2014–2020 panel and is shown as deployed-system output rather than as evidence of anticipatory skill.

### Calibration, exceedance probabilities, and alert tiers

An early-warning framework that issues probabilistic alerts is only as trustworthy as the probabilities it reports, so we assessed calibration directly. Prediction intervals were first constructed by resampling in-sample residuals; evaluated against held-out data, these intervals were over-confident. We therefore applied a time-aware split-conformal residual calibration procedure, using only out-of-sample errors observed before the evaluation point [23]. Exceedance probabilities were evaluated with the Brier score, a proper score for probabilistic forecasts that is also used in health decision-support contexts to assess the quality of probability judgments [24,25,50].

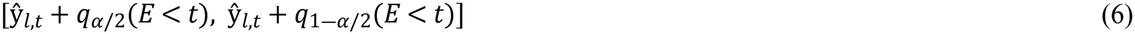

where the interval is centred on the point forecast ŷ*_l,t_* and *q_α_*_/2_, *q*_1―*α*/2_ are quantiles of the pool *E* < *t* of out-of-sample forecast errors observed strictly before month t, ensuring no future information is used.

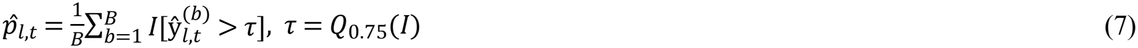

where p̂_l,t_ is the exceedance probability, 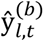 the b-th of B conformal predictive draws, 1[·] the indicator function, and τ the high-risk threshold (the 75th percentile of the incidence distribution; 6.9 per 1,000 for Ogun).

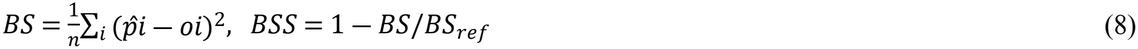

where BS is the Brier score, p̂^i^ the predicted exceedance probability, o_i_∈ {0,1} the observed exceedance, and BSS the Brier skill score relative to BS_ref computed from a per-LGA, per-calendar-month seasonal climatology (the historical exceedance frequency for each LGA in the target calendar month, using strictly prior data); skill relative to the overall base exceedance rate is also reported.

#### Alert tiers

Each LGA-month was assigned to a tier according to its calibrated exceedance probability: alert (p̂ ≥ 0.85), warning (0.65 ≤ p̂ < 0.85), or watch (0.40 ≤ p̂ < 0.65); LGA-months below 0.40 were not assigned a tier. Predictive distributions were approximated with B = 400 conformal draws.

### Benchmarking against classical forecasting models

To establish whether the additional complexity of the machine-learning forecaster was warranted, we benchmarked the operational model against ARIMA, the standard univariate baseline [51]. A separate ARIMA(1,1,1) model was fitted to each LGA’s own history and used to forecast the same held-out months as the operational model, so the two approaches were compared on identical targets; on the rare occasions an LGA’s ARIMA failed to converge, a last-value (naïve) forecast was substituted. Paired forecast errors were compared with the Diebold–Mariano test [52] using the Harvey–Leybourne–Newbold small-sample correction [53] under both absolute- and squared-error loss, supported by a moving-block bootstrap confidence interval on the loss differential.

The per-LGA benchmark was a non-seasonal ARIMA(1,1,1) model, specified in S1 Text. Equal predictive accuracy was tested with the Diebold–Mariano statistic on the paired loss differential, with the Harvey–Leybourne–Newbold small-sample correction (S1 Text). Loss was evaluated under both absolute-error and squared-error definitions; at the one-step horizon the statistic is referred to a Student t distribution with n − 1 degrees of freedom, and a negative statistic indicates lower loss for the machine-learning model.

### Environmental interpretation (Track 1) and cross-area comparison

We interpreted the environmental (Track 1) model using SHAP values, which attribute each prediction to its features [26,27], computed with a tree-based explainer; the explainer type and software versions are listed in S2 Table and the analysis code. SHAP dependence curves were used to inspect non-linear response shapes rather than merely ranking variables; recent biomedical XAI work further shows that SHAP interaction visualisations can reveal hidden feature-interaction patterns that are not captured by marginal importance alone [54]. We therefore treated the present SHAP curves as interpretable response summaries and not as a complete interaction analysis. To provide an independent check, we fitted GAM smooths for the same key covariates [55].

Predictions were attributed to features through the additive SHAP decomposition (S1 Text), in which each prediction is expressed as a base value plus one contribution per feature. SHAP values are interpreted as associations, not causal effects.

As an interpretable cross-check, a generalised additive model with penalised spline smooth terms was fitted (S1 Text): a Gaussian additive model (pygam LinearGAM) fitted to incidence with penalised B-splines.

#### Negative-binomial regression

As a parametric cross-check on the direction, curvature, and statistical support of the environmental associations, a negative-binomial generalised linear model was fitted (statsmodels) to monthly confirmed case counts with a log-population offset, so that coefficients are interpretable as incidence rate ratios. The model included ten environmental covariates — vegetation greenness, daytime land-surface temperature, contemporaneous and one-month-lagged rainfall, topographic wetness, surface-water occurrence, and night-time lights — together with the COVID-19 period indicator, and excluded the autoregressive incidence terms so that the estimates describe environmental associations rather than temporal persistence. Quadratic terms were included for the three covariates whose GAM smooths indicated unimodal responses (vegetation greenness, topographic wetness, and surface-water occurrence); each was mean-centred before squaring, so that its linear coefficient represents the slope at the covariate’s mean rather than at zero, which lies outside the observed range for all three. The dispersion parameter was estimated by maximum likelihood (α = 0.283) rather than fixed, and standard errors were clustered by Local Government Area to account for repeated monthly observation of the same twenty units. Each driver was assessed by a joint Wald test on its linear and quadratic terms together rather than on individual coefficients. Because cluster-robust inference is asymptotic in the number of clusters and only twenty were available, the resulting p-values should be read as approximate. The full model is reported in S8 Table.

#### Cross-area response-shape comparison

To test whether environmental response shapes transfer beyond Ogun, the environment-only (Track 1) specification was refitted separately to the state-level monthly series for Nasarawa, Kwara, and Zamfara, using environmental covariates extracted and engineered with the same pipeline, and SHAP dependence curves were computed in each area. For each time-varying driver (vegetation greenness, rainfall, and daytime land-surface temperature), quantile-binned SHAP response curves were smoothed and interpolated onto a common normalised feature grid, and agreement between each pair of areas was summarised as the correlation of the curves. Terrain-derived covariates (topographic wetness and surface-water occurrence) were excluded from this comparison because they are effectively constant within a single state series and act in the Ogun model as between-LGA spatial contrasts.

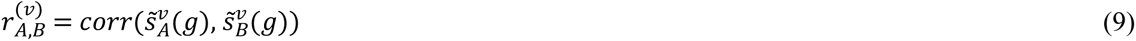

where 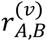 is the response-shape correlation for driver v between areas A and B, and 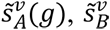 (*g*) are the smoothed SHAP dependence curves interpolated onto a common feature grid g.

#### Intervention-coverage context

To characterise between-area differences that the environmental covariates cannot observe, insecticide-treated-net (ITN) coverage was estimated for the four study areas from the 2013 Nigeria Demographic and Health Survey, the nearest intervention survey to the study period. Household ITN ownership, population access to an ITN, ITN use, use among those with access, and indoor residual spraying were estimated from person-level records with survey sampling weights; 95% confidence intervals were cluster-robust for ownership, use, and spraying, and cluster-bootstrapped for access. The indicators were compared descriptively with mean study-period incidence across the four areas using Spearman rank correlation. To establish whether coverage could be resolved at the scale at which the forecasting model operates, the displaced survey-cluster coordinates were spatially joined to the Ogun LGA boundaries and counted per LGA.

### Operational workflow (Algorithm 1)

The estimation, calibration, and alerting steps were assembled into an operationally oriented monthly workflow, implemented and retrospectively evaluated but not yet evaluated prospectively, that ingests routine and satellite data, generates calibrated exceedance probabilities and alert tiers per LGA, and exports dashboard-ready outputs (Algorithm 1).

#### Algorithm 1.

Monthly early-warning workflow (implemented and retrospectively evaluated).

1. Ingest the latest monthly DHIS2 confirmed-case data for each LGA and append to the panel.
2. Extract or update Earth-observation covariates for the target month via Google Earth Engine (Landsat 8, MODIS, CHIRPS, SRTM, JRC, VIIRS).
3. Construct lagged, anomaly, and seasonal features (subject to the baseline caveat under ‘Validation design and leakage control’).
4. Update or retrain the operational (Track 2) model on data preceding the target month.
5. Generate the short-lead estimate of incidence per 1,000 for each LGA.
6. Estimate the predictive interval using the time-aware split-conformal procedure, drawing on out-of-sample errors observed strictly before the current step.
7. Compute the threshold-exceedance probability from the calibrated predictive distribution.
8. Assign each LGA to a watch, warning, or alert tier.
9. Export estimates, calibrated probabilities, alert tiers, and plain-language drivers to the dashboard and notification workflow.

### Ethics statement

This study analysed routine, aggregated, fully de-identified malaria surveillance records containing no personal identifiers, together with publicly available satellite-derived environmental data. No individual-level or identifiable patient information was accessed, and no human participants were recruited or contacted; ethical approval and informed consent were therefore not required for this secondary analysis of routine aggregate data. Access to the District Health Information System 2 records was authorised by the Ogun State Ministry of Health.

## Results

Results are reported in the order a user meets them: forecasting accuracy and its comparison with a classical benchmark; the reliability of the reported uncertainty; the environmental associations and how far they transfer; and the operational alert output. Point accuracy and calibration are not equivalent. A model can match a classical forecaster on point accuracy while reporting intervals that are badly over-confident, and it is the calibration of those intervals that determines whether a threshold-exceedance probability can be acted upon.

### Data quality and descriptive malaria patterns

Reporting completeness was high and improving across the panel: 98.9% of expected LGA-months were present, rising from 96% in the earliest years to complete reporting from 2017 onward, and all confirmed-case values were integer-valued. The cumulative-sum test of the aggregate reporting series gave no evidence of a structural break inconsistent with the known DHIS2 reporting timeline; a transient deviation coincided with the 2020 COVID-19 disruption. In approximately 2.3% of under-five records, confirmed cases exceeded reported fever cases for the same stratum; the main results were insensitive to excluding these records. Averaged across 2014–2020, confirmed incidence followed a bimodal seasonal cycle: a primary mid-year peak around July and a secondary rise in November, separated by a relative August–September trough, with the same pattern evident in both the under-five and five-and-over age groups (Fig 2). The series also showed a marked disruption during the 2020 COVID-19 period and substantial between-LGA heterogeneity in long-term means.

**Fig 2.**
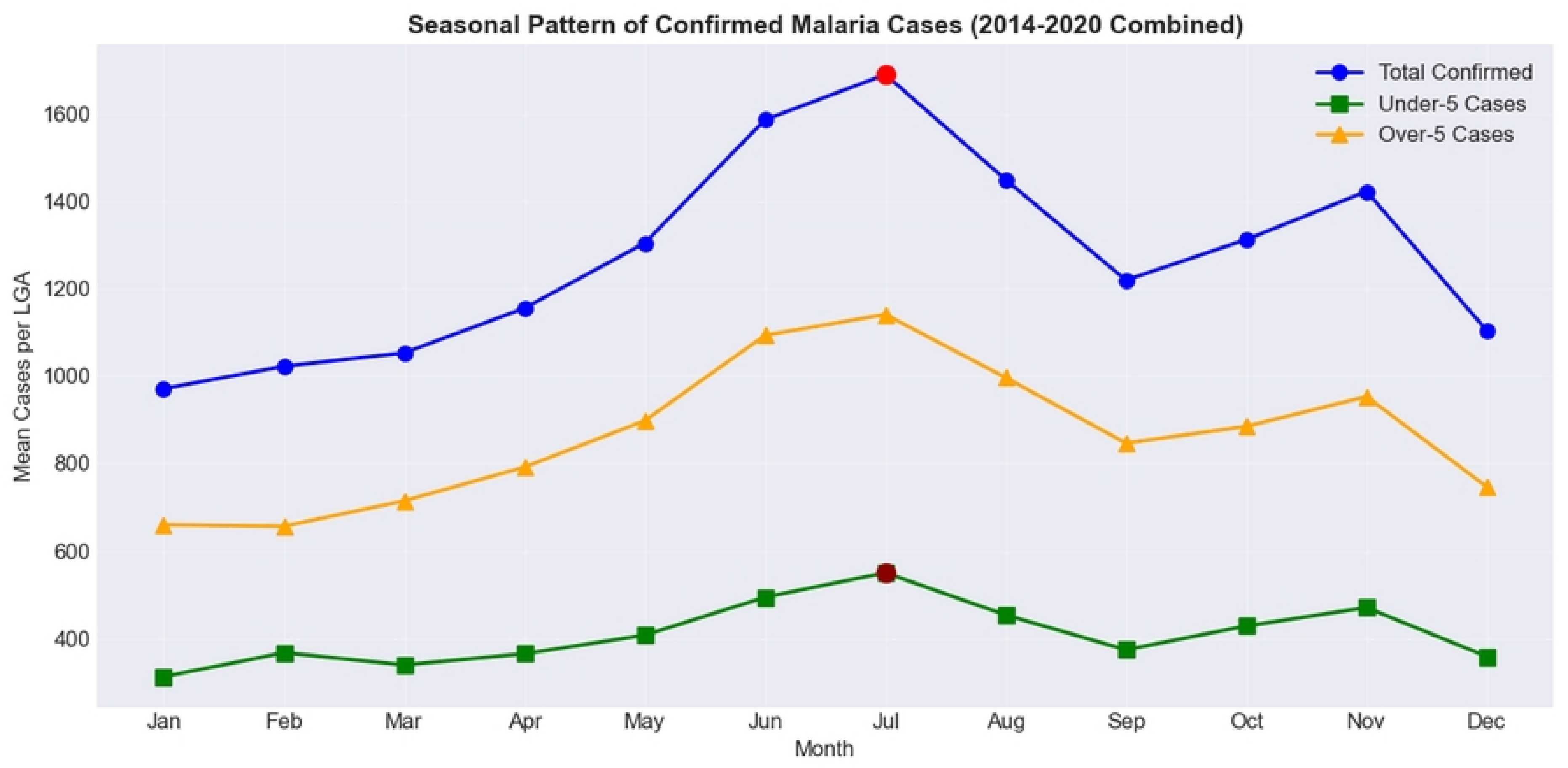
Seasonal pattern of confirmed malaria cases, averaged across 2014–2020. Mean confirmed cases per LGA by calendar month for total confirmed cases and for the under-five and five-and-over age groups. The series is bimodal, with a primary peak around July (highlighted) and a secondary rise in November; the same shape holds across age groups. This seasonal structure motivates the sampling of retrospective forecast months at the July peak and the November secondary rise.

### Short-lead forecasting performance and comparison with ARIMA

The operational model (Track 2, environmental plus autoregressive features) produced informative monthly short-lead estimates under rolling-origin validation, with R² = 0.48 across the full panel, rising to 0.58 once the COVID-affected months of 2020 were excluded; under random k-fold cross-validation, retained only as a seen-LGA reference, the same specification reached 0.62.

To make this skill spatially concrete and to confirm that it reflects anticipation rather than in-sample recall, we generated genuine one-month-ahead forecast maps for selected historical months, each produced by retraining the operational model on data preceding the target month only, with calibration and threshold set from strictly prior information (‘Validation design and leakage control’). Fig 3 shows the July 2019 forecast, in which the model — blind to July 2019 and all later months — anticipated the peak-season high-risk cluster in the central and eastern LGAs (Ewekoro and the Ijebu axis). Corresponding maps for five further months spanning both seasonal phases across 2018–2020 are provided in S1–S5 Figs. As an additional visual check, placing the July 2018 forecast beside the incidence subsequently observed that month reproduces the observed spatial ordering of risk across the twenty areas (rank correlation ρ = 0.90; sixteen of twenty areas placed on the correct side of the high-risk threshold), while showing the expected limits of any single-month forecast — the observed peak in Ijebu North East is under-predicted (S6 Fig) — and the same broad correspondence is visible in the other retrospective months (S1–S5 Figs). These map comparisons are illustrative; forecast skill is quantified by the rolling-origin and calibration results reported here, not by any single month.

**Fig 3.**
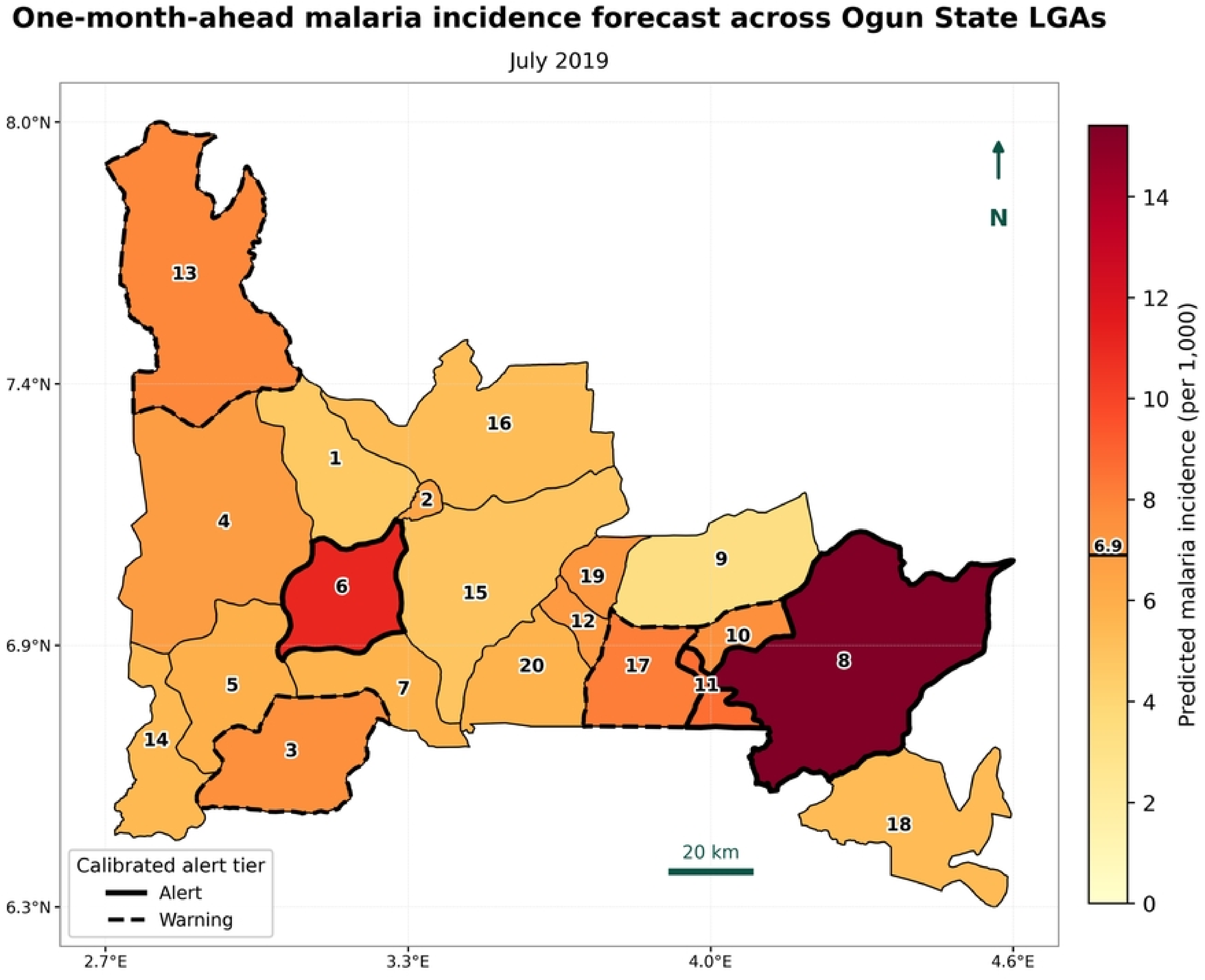
Retrospective one-month-ahead forecast for July 2019, a peak-transmission month. Predicted malaria incidence per 1,000 by LGA, with calibrated alert tiers (solid outline, Alert; dashed, Warning). The forecast was produced by a model retrained only on data before July 2019, with anomaly baselines, conformal calibration, and the high-risk threshold all derived from strictly prior information; the month was therefore unseen during training. The colour scale is shared across all retrospective maps (Fig 3 and S1–S5 Figs) for comparability. LGA numbers follow the index in Fig 1; boundaries are from the national administrative-level-2 dataset in geographic coordinates (EPSG:4326).

Against a well-specified per-LGA ARIMA benchmark on identical held-out targets, the machine-learning model held no point-accuracy advantage: mean absolute percentage error was 22.1% versus 21.1% for ARIMA, a difference not statistically distinguishable from zero. The Diebold–Mariano test with the Harvey–Leybourne–Newbold correction returned p = 0.315 (absolute-error loss) and p = 0.711 (squared-error loss), and the moving-block bootstrap confidence interval on the loss differential spanned zero. On point accuracy, the two approaches are statistically indistinguishable (Fig 4).

**Fig 4.**
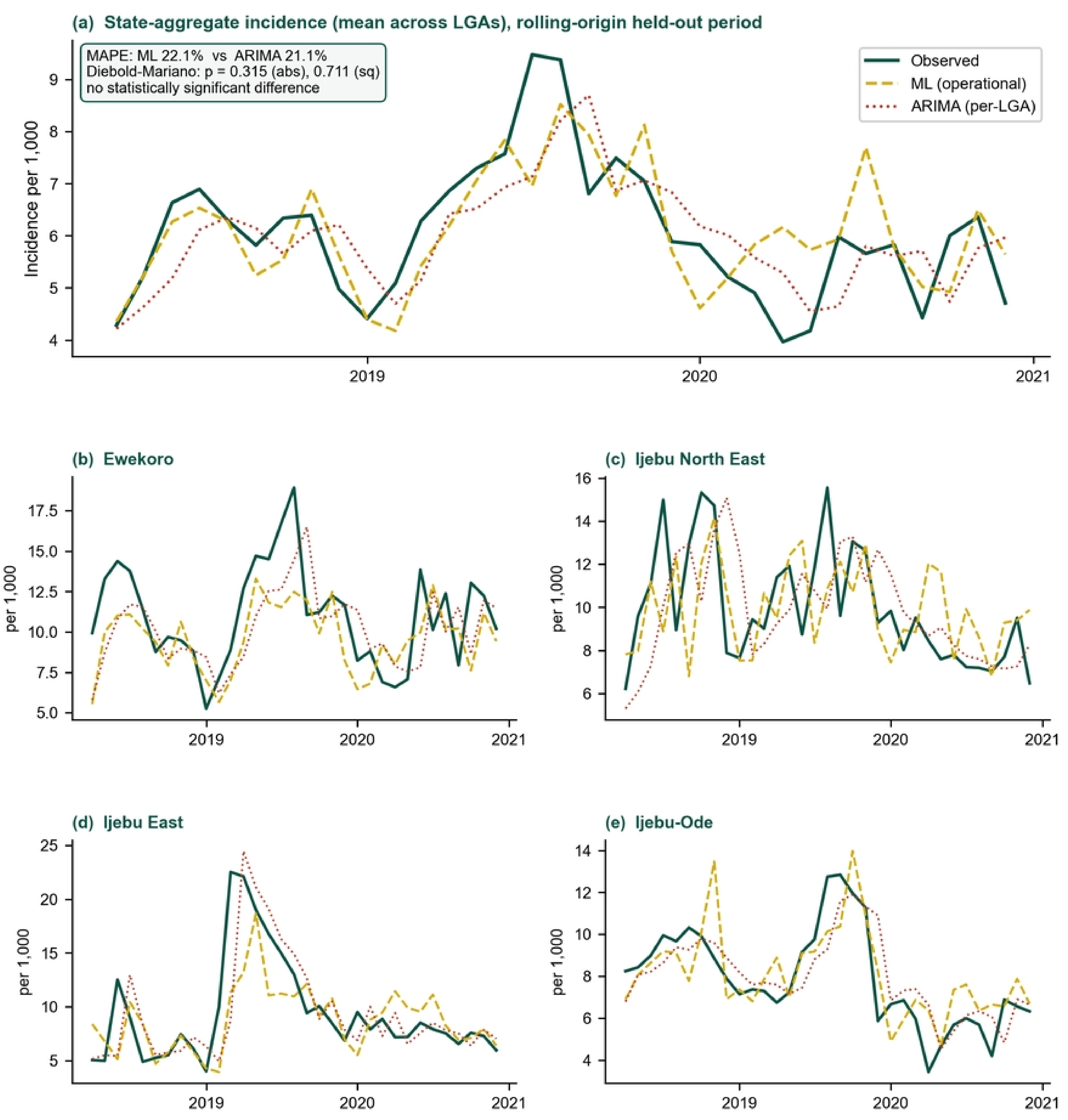
Short-lead early-warning performance of the operational model versus ARIMA. Rolling-origin forecasts of monthly malaria incidence per 1,000 are compared against per-LGA ARIMA(1,1,1) baselines on identical held-out targets. Differences in point accuracy were not statistically significant under the Diebold–Mariano test with the Harvey–Leybourne–Newbold small-sample correction, establishing parity with the classical baseline. (a) State-aggregate malaria incidence (mean across the 20 LGAs) over the rolling-origin held-out period: observed (solid), the operational machine-learning model (dashed), and the per-LGA ARIMA benchmark (dotted). Annotated with mean absolute percentage error (ML 22.1% vs ARIMA 21.1%) and the Diebold–Mariano test (p = 0.315 absolute-error loss, 0.711 squared-error loss), indicating no statistically significant difference in point accuracy. (b–e) Observed, ML, and ARIMA series for representative LGAs (Ewekoro, Ijebu North East, Ijebu East, and Ijebu-Ode).

### Calibration and exceedance-probability reliability

Point-accuracy parity did not extend to the trustworthiness of the reported uncertainty. Naive in-sample residual intervals were over-confident: nominal 95% intervals contained only 61.3% of held-out observations, so roughly two in five outcomes fell outside an interval the model presented as near-certain. The time-aware split-conformal procedure restored coverage to 93.2% at the same nominal level, and to 86.9% and 76.3% at the 90% and 80% levels (Fig 5; Table 4). Calibration improved the probabilities themselves, not only the intervals. The Brier score for threshold exceedance fell from 0.130 under naive intervals to 0.116, giving a Brier skill score of 0.293 against a per-LGA seasonal climatology and 0.444 against the overall base rate (Table 4). The climatological reference is the demanding comparison, because it already encodes each LGA’s own seasonal pattern — the information a surveillance officer would use without any model — so skill measured against it reflects what the framework adds rather than what the season alone explains.

**Fig 5.**
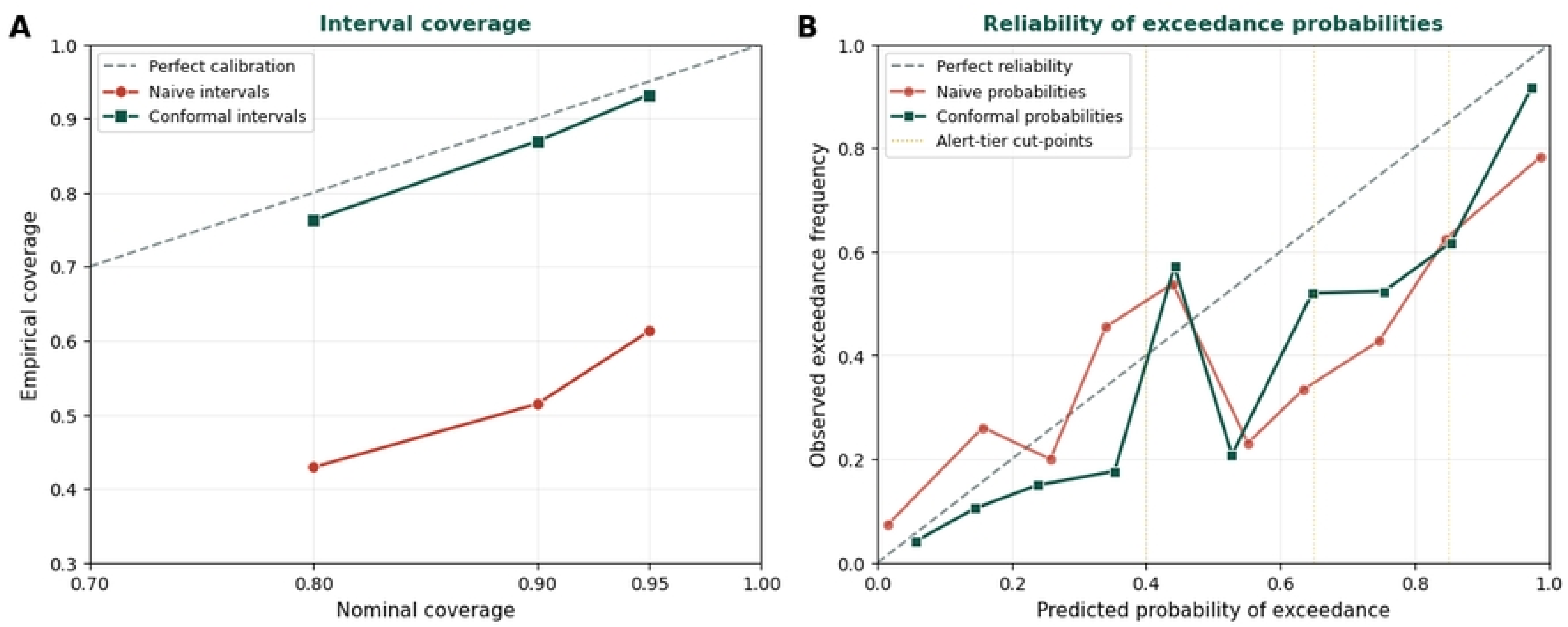
Interval calibration and reliability of threshold-exceedance probabilities. (A) Empirical coverage of nominal prediction intervals under naive in-sample residual intervals and time-aware split-conformal intervals across nominal coverage levels; at the 95% nominal level, coverage improved from 61.3% to 93.2%. (B) Reliability diagram for threshold-exceedance probabilities, with predicted probabilities binned against observed exceedance frequency. In both panels the dashed diagonal denotes perfect calibration. Conformal probabilities were used for the final alerting workflow and achieved a Brier skill score of 0.29 relative to a per-LGA seasonal climatology (0.44 relative to the overall base rate).

**Table 4.** Short-lead early-warning and calibration performance summary. Coverage at the 80% and 90% prediction-interval levels is given in S2 Table, and the full five-model comparison in S1 Table.

| **Evaluation target** | **Metric** | **Result** | **Interpretation** |
|---|---|---|---|
| Track 2, rolling-origin | R<sup>2</sup> | 0.482 | Operational short-lead skill |
| Track 2, rolling-origin (COVID excluded) | R<sup>2</sup> | 0.576 | Skill under normal conditions |
| Track 2, random k-fold | R<sup>2</sup> | 0.622 | Seen-LGA reference (optimistic) |
| Track 1 (env-only), k-fold | R<sup>2</sup> | 0.521 | Best of env-only models |
| XGBoost vs ARIMA | MAPE | 22.1% vs 21.1% | Statistically indistinguishable |
| Diebold–Mariano (abs / sq loss) | p-value | 0.315 / 0.711 | No significant difference |
| Interval coverage (95% nominal) | Naive → conformal | 61.3% → 93.2% | Conformal restores calibration |
| Interval coverage (90% / 80%) | Conformal | 86.9% / 76.3% | Near-nominal |
| Exceedance probability | Brier score | 0.116 (vs 0.130 naive) | Lower is better |
| Exceedance probability | Brier skill score | 0.293 | Skill over per-LGA seasonal climatology |
| Exceedance probability | Brier skill score | 0.444 | Skill over overall base rate (reference) |

The operational consequence of over-confidence is visible in individual cases. For December 2020, naive intervals assigned Ijebu North East an exceedance probability of 0.84 against a calibrated 0.67 (Table 5): the difference between a near-certain call and a genuinely marginal one, and so between a response dispatched automatically and one that is weighed. Because over-confident intervals compress probabilities toward zero and one, they place most units in extreme tiers and leave no basis for triage; an alerting system in which almost everything is an alert carries the same information as one with no alerts at all.

**Table 5.** Example operational alert output, December 2020 (selected LGAs; full 20-LGA table in S4 Table).

| **LGA** | **Forecast /1,000** | **Threshold /1,000** | **Naive P(exceed)** | **Calibrated P(exceed)** | **Tier** |
|---|---|---|---|---|---|
| Ewekoro | 10.1 | 6.9 | 1.00 | 0.98 | Alert |
| Ijebu North East | 7.5 | 6.9 | 0.84 | 0.67 | Warning |

Calibrated probabilities are the conformal exceedance probabilities from the deployed dispatch output (Eq. 7).

### Environmental response shapes and their cross-area consistency (Track 1)

Track 1 was fitted as an inference instrument rather than a forecaster: its purpose is to characterise environmental response shapes, not to anticipate incidence levels, for which the operational Track 2 model is used. Among the candidate learners screened by k-fold cross-validation, gradient boosting was the strongest (R² = 0.52, seen-LGA reference), with the additive GAM trailing it (full five-model comparison in S1 Table). Two independent interpretation methods agreed on the same response shapes (Fig 6): SHAP attributions reproduced the shapes fitted independently by the GAM smooth terms — an inverted-U in vegetation greenness peaking near NDVI 0.70; a rising-then-saturating rainfall response levelling off around 180 mm and stronger at one-to-two-month lag; a broadly monotone decline with land-surface temperature; unimodal responses to topographic wetness and surface-water occurrence; and a negative association with night-time lights, interpreted cautiously as a proxy for urbanisation and related socioeconomic or health-system differences. A negative-binomial count model fitted to confirmed case counts with a log-population offset reproduced the sign and curvature of all seven environmental terms tested, and placed the vegetation optimum at NDVI ≈ 0.66, close to the value of ≈ 0.70 recovered independently by the GAM smooth. Vegetation greenness (joint Wald p = 0.0003), one-month-lagged rainfall (p < 0.0001; 9.9% higher incidence per additional 100 mm, 95% CI 6.4–13.6%), and the inverted-U in surface-water occurrence (p < 0.0001) reached conventional significance, whereas daytime land-surface temperature, contemporaneous rainfall, topographic wetness, and night-time lights did not. The covariates retaining significance were those that vary within an LGA over time, while the near-static per-LGA terms did not — the same within- versus between-unit division that the leave-one-LGA-out evaluation shows operationally (S8 Table). These relationships are interpreted as ecological associations rather than causal effects.

**Fig 6.**
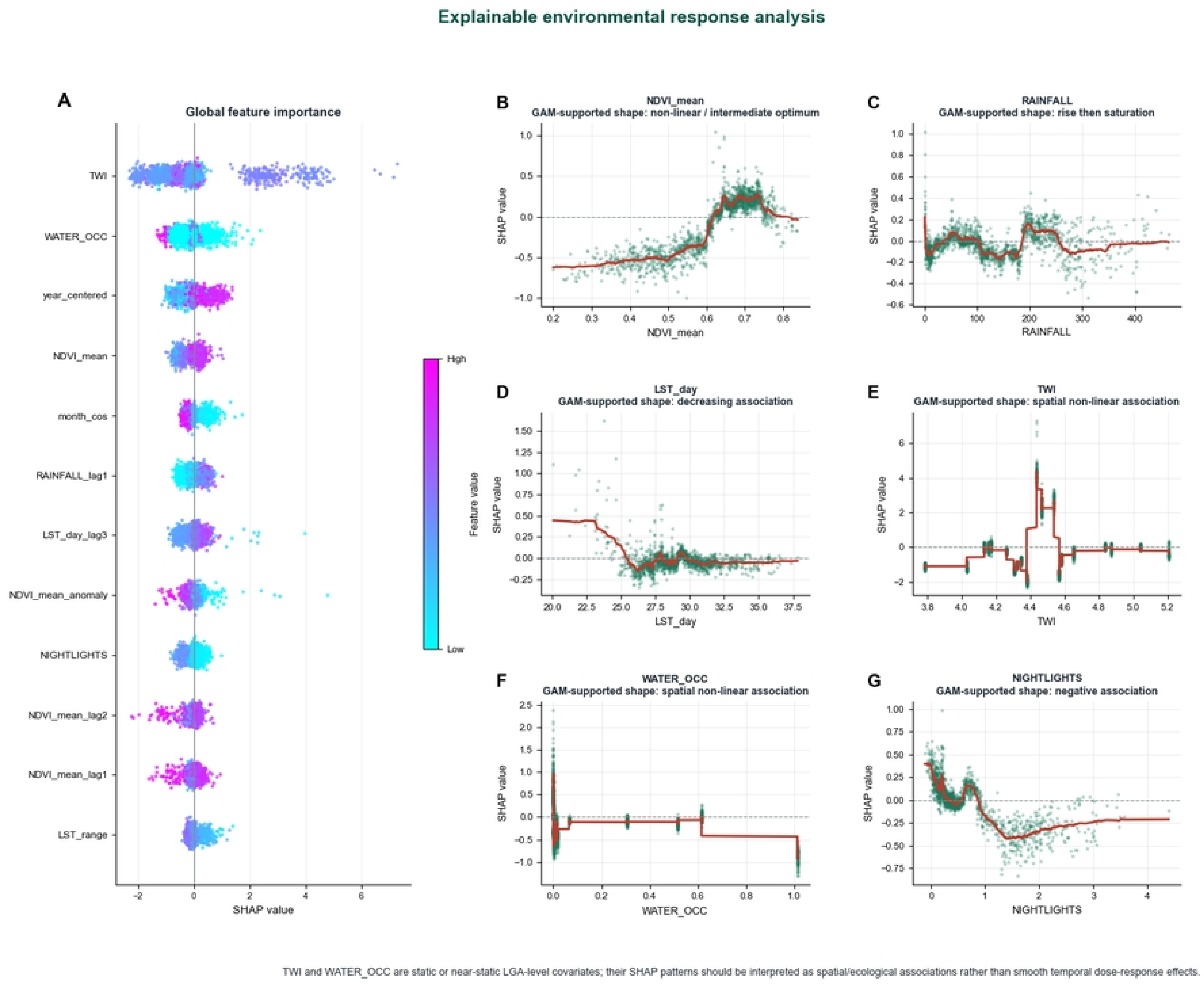
Explainable environmental response analysis from the environment-only model (Track 1). SHAP attributions characterise the direction and shape of each covariate’s association with malaria incidence, cross-checked against independently fitted GAM smooth terms and a negative-binomial regression. Associations are interpreted as response shapes rather than causal effects. Panel A shows SHAP global feature importance for the environmental model. Panels B–G show SHAP dependence plots for selected environmental predictors, with smoothed SHAP response curves used to compare model-derived associations with GAM-supported response shapes. NDVI showed a non-linear response consistent with an intermediate vegetation optimum, rainfall showed a rise-and-saturation pattern, daytime land-surface temperature showed a decreasing association, and night-time lights showed a negative association interpreted cautiously as a proxy for urbanisation and related socioeconomic or health-system differences. TWI and surface-water occurrence are static or near-static LGA-level covariates and should be interpreted as spatial/ecological discriminators rather than smooth temporal dose-response effects. These patterns are ecological associations and should not be interpreted causally.

The cross-area comparison of Track 1 response shapes (Fig 7) showed a clear split: the vegetation–malaria relationship was consistent across all four areas (pairwise shape correlation r = 0.66–0.94), whereas rainfall and temperature relationships were zone-specific (r ≈ −0.27 to +0.85), in places reversing in direction between the humid southwest and the Sahelian northwest. Environmental predictors are therefore informative across these settings but partly context-dependent in functional form.

**Fig 7.**
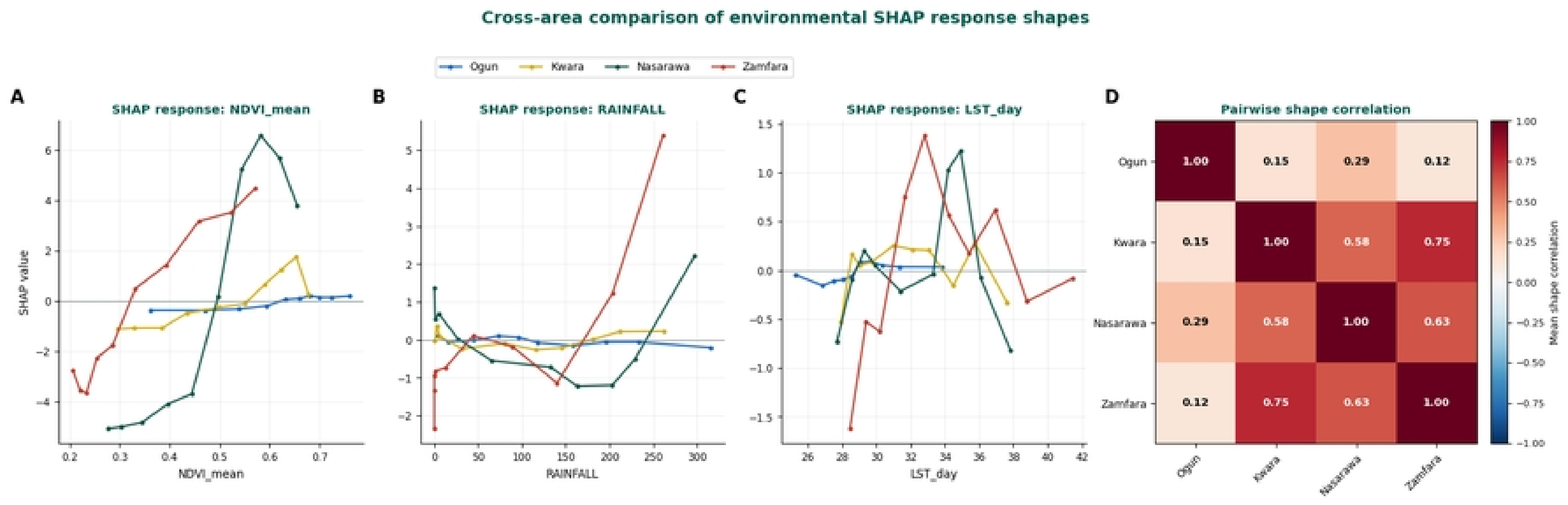
Cross-area comparison of environmental SHAP response shapes across the four study areas. Panels A–C show the SHAP response shapes for NDVI_mean, rainfall, and daytime land-surface temperature (LST_day), respectively, for Ogun, Kwara, Nasarawa, and Zamfara. Panel D shows the pairwise correlations between the response shapes across the four study areas.

### Spatial transferability to unseen LGAs

Moran’s I on the operational model’s residuals was not significant (I ≈ −0.29, z ≈ −1.60), giving no evidence of residual spatial clustering at the limited power of 20 areal units. Under leave-one-LGA-out validation of the environment-only (Track 1) model, skill collapsed to a negative R²: the model could not anticipate the baseline incidence of an LGA it had never seen. This pattern is consistent with unmeasured intervention coverage and health-system differences — factors the environmental covariates do not observe — rather than with the environmental gradients the model has learned [56–58], and is reported as a characterised property of the framework, not a tuning failure. This is consistent with the division of labour built into the two-track design: the environmental covariates inform the shape of the incidence response (Track 1, interpretation) but not its between-LGA level, which the operational model recovers from each LGA’s own autoregressive history (Track 2).

Insecticide-treated-net (ITN) coverage was estimated for the four study areas from the 2013 Nigeria Demographic and Health Survey [59]. Weighted ITN use ranged from 7.2% in Zamfara to 17.0% in Ogun, and population access from 10.4% to 19.9%, each estimated from 22–24 survey clusters per area. The proportion of those with access who used a net was higher in Ogun (85.5%) than in the three northern areas (65–69%). Across the four areas, ITN use and access both varied inversely with mean study-period malaria incidence (Spearman ρ = −0.80; with four areas this is descriptive rather than inferential). Indoor residual spraying was negligible in all four areas. Within Ogun, the 24 survey clusters were distributed at most three to a single LGA, with five of the twenty LGAs containing none, so intervention coverage could not be resolved at the LGA scale at which the forecasting model operates (S5 Table, S6 Table).

### Operational alert output (December 2020)

In the monthly workflow, the calibrated model estimates each LGA’s probability of exceeding the high-risk threshold (in Ogun, the 75th percentile, 6.9 per 1,000) and assigns tiers accordingly. For December 2020 (Fig 8; Table 5), two of 20 LGAs crossed an alert threshold — Ewekoro (alert; calibrated exceedance probability 0.98) and Ijebu North East (warning; 0.67) — with the marginal case, Ijebu North East, illustrating how calibration tempers borderline alerts relative to the over-confident naive intervals. The full alert table is provided in S4 Table.

**Fig 8.**
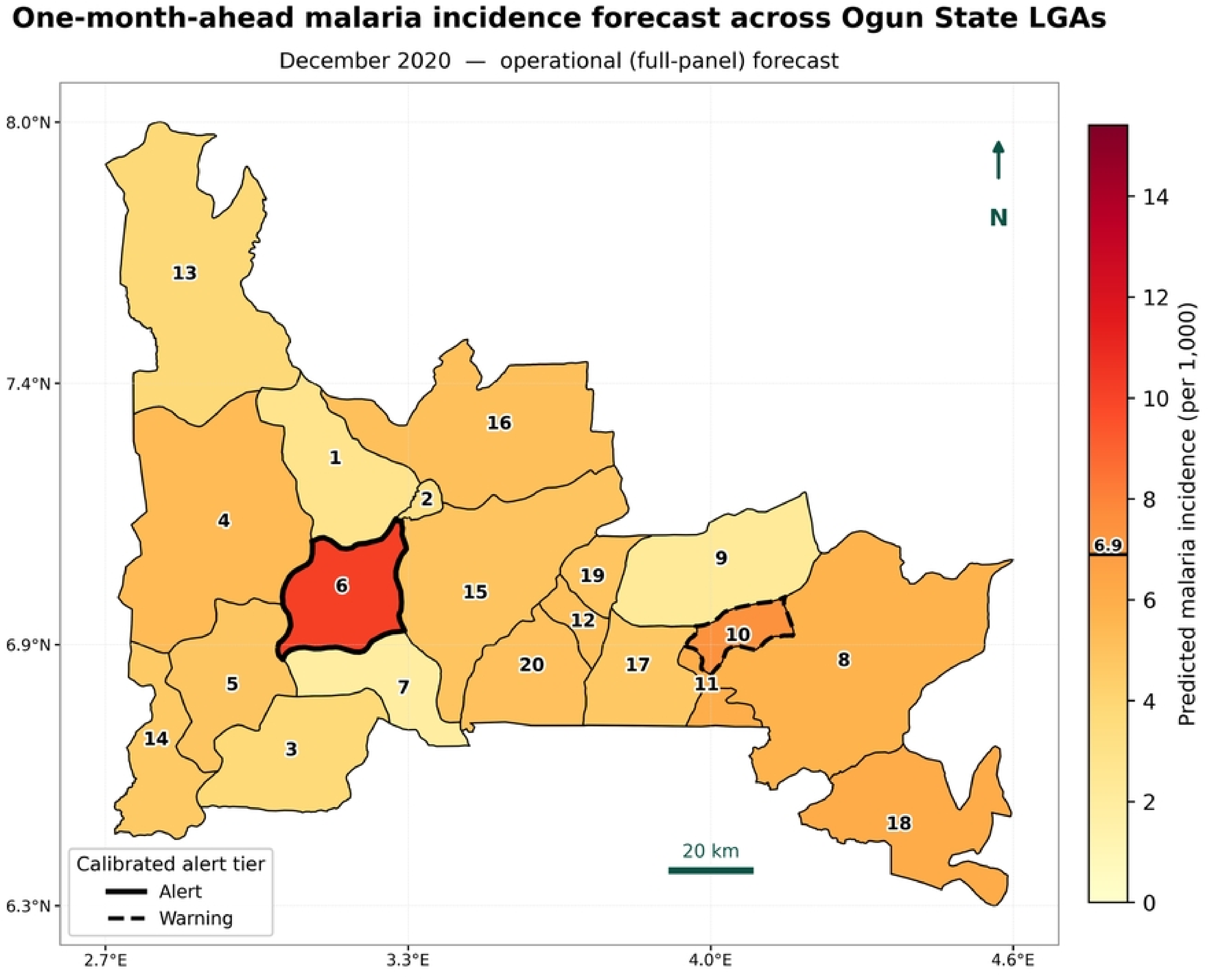
Operationally oriented forecast output for December 2020. Predicted malaria incidence per 1,000 by LGA with calibrated alert tiers, produced by the operational model fitted on the full 2014–2020 panel (Table 5; full 20-LGA output in S4 Table). Unlike the retrospective maps (Fig 3, S1–S5 Figs), which retrain per origin to demonstrate anticipatory skill, this figure shows the alert surface the deployed full-panel model emits for the most recent month; the two are therefore expected to differ slightly for the same month. LGA numbers follow the index in Fig 1; boundaries are from the national administrative-level-2 dataset in geographic coordinates (EPSG:4326).

## Discussion

### Principal findings

This study developed and retrospectively evaluated a calibrated, explainable machine-learning early-warning framework for malaria at Local Government Area scale, using seven years of routine DHIS2 surveillance combined with Earth-observation environmental covariates. Four findings follow. First, the operational model anticipated monthly incidence with accuracy comparable to a carefully fitted per-LGA ARIMA benchmark, but no better: the difference in mean absolute percentage error was not statistically distinguishable from zero under the Diebold–Mariano test. Second, and in contrast, the uncertainty the model reported was not trustworthy until it was calibrated — naive residual intervals covered only 61.3% of held-out observations at a nominal 95% level, while time-aware conformal calibration restored coverage to 93.2% and yielded exceedance probabilities with demonstrable skill over a per-LGA seasonal climatology. Third, the environmental associations the model learned were biologically coherent and were reproduced by three methods resting on different assumptions, but only the vegetation response transferred consistently across ecological zones; rainfall and temperature responses were zone-specific. Fourth, the framework could not anticipate the baseline incidence of an LGA it had never seen, and the covariates that retained statistical support were those varying within LGAs over time rather than between them — two independent indications that between-unit differences are set by factors these data do not observe.

Taken together, the contribution is not predictive superiority but calibrated, interpretable and honestly bounded decision support built from data a malaria programme already collects.

### Relation to prior early-warning systems and the case for calibrated decision support

The two closest sub-national West African early-warning systems each share part of this design: the Benin system of Gbaguidi et al. [17] is similar in intent, and the Burkina Faso system of Harvey et al. [16] is the stronger precedent, being temporally validated, calibrated, and validated as a tiered alert. The present work therefore does not claim to introduce calibrated or tiered early warning where none existed; rather, it adds three elements that neither system provides. First, it treats the environmental covariates as objects of interpretation, not merely prediction: response shapes are recovered by SHAP, independently cross-checked against generalised additive model smooths and a negative-binomial count model with a population offset, and compared across ecological zones to establish which relationships transfer, whereas Harvey et al. retained only rainfall among environmental features and Gbaguidi et al. reduced climate to two principal-component-selected variables. Second, it benchmarks the forecaster formally against ARIMA using the Diebold–Mariano test, and reports parity rather than asserting superiority. Third, it reports a leave-one-LGA-out evaluation that characterises the limit of spatial transfer as a property of the method rather than presenting only aggregate accuracy. Taken together, these distinguish the contribution as one of honest, interpretable, formally benchmarked early warning, rather than a new claim to predictive performance. Table 6 sets out how the present framework compares with these two systems and with the Senegalese district-level forecasting study of Ly et al. [12] across the design axes that determine whether a forecast can be acted upon.

**Table 6.** Design comparison of the present framework with the closest published sub-national malaria early-warning and forecasting systems in West Africa. Entries describe study design rather than comparative performance; the studies differ in setting, outcome definition, and period, and their reported accuracies are not directly comparable.

| **Design axis** | **Present study (NMEWS)** | **Ly et al. [12]** | **Gbaguidi et al. [17]** | **Harvey et al. [16]** |
|---|---|---|---|---|
| Setting and spatial unit | Ogun State, Nigeria; 20 Local Government Areas | Southeast Senegal; 13 health districts | Northern Benin; districts | Burkina Faso; health facilities |
| Environmental covariates retained | Vegetation greenness, land-surface temperature, rainfall, topographic wetness, surface-water occurrence, night-time lights, with lags and anomalies | Humidity, soil moisture, precipitation, solar radiation, temperature | Climate variables reduced to two principal components | Rainfall only |
| Intervention covariates | Not available at LGA-month scale; assessed descriptively at area level | ACT, seasonal chemoprevention and IPTp coverage included as predictors | Not reported | Not reported |
| Validation scheme | Rolling-origin with retraining at each origin | Fixed chronological split (2016–2019 train, 2020 test, 2021 validation) | Random data splits | Temporal validation |
| Classical time-series benchmark | ARIMA, compared by Diebold–Mariano test | None reported | None reported | None reported |
| Uncertainty quantification | Split-conformal prediction intervals | Bootstrap 95% intervals, reported descriptively | None reported | Calibrated predictive intervals |
| Probability calibration assessed | Yes — interval coverage and Brier skill score | Not assessed | Linear slope–intercept adjustment only | Yes |
| Interpretation of environmental response shapes | SHAP, cross-checked against GAM smooths and a negative-binomial count model | SHAP feature importance | Not reported | Not undertaken |
| Spatial transfer to unseen units | Leave-one-LGA-out; reported as a limit of the method | Not evaluated | Not evaluated | Not evaluated |
| Operational output | Calibrated tiered exceedance probabilities and monthly alert map | Web forecasting application | Outbreak-warning application | Precision–recall-validated tiered alert |

That a gradient-boosting model with many environmental predictors matched, but did not significantly outperform, a univariate ARIMA model at short lead is expected: recent and seasonal case history already carry much of the short-horizon signal, and the satellite covariates may add more value for explanation, threshold probabilities, or longer-lead planning than for one-month point estimates. This finding is consistent with broader forecasting literature showing that statistical and machine-learning models have context-dependent advantages and should be compared formally rather than assumed to have a universal ranking [60,61].

Four evaluation axes can be distinguished: point accuracy, interval coverage, probability calibration, and decision-oriented alert classification. Parity with ARIMA concerns only the first. The naive intervals were badly over-confident, which operationally produces degenerate alerts with no basis for triage; time-aware conformal calibration restored near-nominal coverage and yielded exceedance probabilities with appreciable skill over climatology [23–25]. This step is omitted in much of the malaria machine-learning literature [12,13]; where calibrated early warning has been achieved, as in the facility-level system of Harvey et al. [16], it relied on a bespoke library-specific tuning procedure, whereas the split-conformal approach used here is model-agnostic and reusable across forecasters, and its skill is reported against a per-LGA seasonal-climatology baseline rather than a flat base rate. Calibration is the difference between a model that scores well in cross-validation and one whose stated risks can be acted upon, and within this framework it is a central contribution beyond point accuracy. This calibration is, however, retrospective; it approximates but does not replace prospective validation under live conditions.

### Environmental response shapes, transferability, and the limits of spatial transfer

The recovered relationships are biologically coherent and were obtained by two methods with different assumptions — post-hoc SHAP attribution [20,26,27,54] and GAM smooth terms [55]— which agreed on the same shapes, with a negative-binomial count model — a third specification differing in both likelihood and outcome scale — reproducing the same shapes in sign and curvature. The vegetation response was the most transferable across areas, while rainfall and temperature responses varied more by ecological zone. Statistical support in the count model followed the same division as the spatial validation: drivers varying within LGAs over time were significant, whereas near-static per-LGA covariates were not. This does not establish causality, but it does suggest that interpretable machine-learning outputs can be checked against ecological expectations and complementary statistical smooths rather than accepted as black-box importance scores.

The clearest limitation is also one of the more useful findings: the model anticipates within-LGA variation well but cannot predict the baseline incidence of an LGA it has never seen. The retrospective forecast maps illustrate the first half of this statement directly: across peak and off-peak months the model anticipated the within-LGA rise and fall of risk in units it had a reporting history for (Fig 3; S1–S5 Figs), even though it cannot place an unseen unit’s baseline. The most plausible explanation is that leading differences in baseline risk between LGAs are set by factors the environmental covariates cannot observe — intervention coverage and health-system access— rather than environmental gradients [56–58]. This delineates the conditions under which the framework applies: it is suited to units with an existing reporting history and is not expected to predict baseline risk for units without one. Survey-based intervention coverage is consistent with this interpretation: across the four study areas, ITN use and access both varied inversely with baseline incidence, the direction expected if unobserved protection contributes to between-area baseline risk (‘Spatial transferability to unseen LGAs’). With only four areas these associations are descriptive rather than inferential, and the rankings are not strictly monotonic — Kwara combined relatively low coverage with low incidence — consistent with intervention coverage being one of several unmeasured between-area drivers rather than the sole determinant.

### Public-health relevance

The framework is intended as decision support for malaria control programmes — in Nigeria, for state malaria elimination teams and surveillance officers — rather than as an autonomous alarm. Its output is designed to fit the monthly rhythm of routine reporting: once an LGA’s confirmed-case counts for a month are entered into DHIS2, the system produces, for each of the twenty LGAs, a predicted incidence, a calibrated probability that incidence will exceed the high-risk threshold, and an alert tier derived from that probability.

What distinguishes a calibrated probability from a ranked score is that it can carry a decision rule. A tier boundary set at a stated exceedance probability means what it says: among the LGA-months assigned to that tier, the threshold is exceeded in approximately that proportion of cases. A programme can therefore choose its own operating point — accepting more false alerts in order to miss fewer outbreaks, or the reverse — and know approximately what the choice costs. A ranked score cannot support that reasoning, and the over-confident intervals produced by naive residuals would place almost every LGA in the highest tier, which is operationally equivalent to issuing no alerts at all.

The tiers are intended to graduate the response rather than to trigger a single action: a watch prompting closer attention to reporting completeness, a warning prompting verification of commodity stocks and supervisory contact, and an alert prompting active case-finding or targeted communication. The actions attached to each tier, and the threshold itself, are programme decisions rather than model outputs and should be set together with the state malaria elimination programme. This framing is aligned with malaria micro-stratification and decision-support work that uses routine surveillance, environmental data, and probability thresholds to identify areas where programme attention should be intensified [62–65].

### Limitations and future work

Several limitations should be borne in mind. Inference is ecological and at the LGA-month level and should not be read as individual risk; the choice of areal unit (the modifiable areal unit problem) and aggregation to LGA boundaries bound the conclusions. DHIS2 data can be affected by reporting completeness, testing practice, care-seeking, commodity availability, and health-system disruptions. The COVID-19 period was treated explicitly, but residual disruption may remain. All evaluation was retrospective: the environmental anomaly baselines were estimated over the study panel and calibration was assessed on historical data, so prospective performance remains to be established. Intervention coverage was not available at LGA-month scale — the nearest survey resolved to at most three clusters per LGA, leaving fine-scale coverage structurally unobserved (‘Spatial transferability to unseen LGAs’) — even though net distribution, chemoprevention, access to diagnosis, health-system capacity, microclimate, land cover, and socioeconomic vulnerability may shape malaria and Anopheles risk in ways not captured by satellite covariates alone [66]. The use of only 20 LGAs limits spatial power, including the interpretation of Moran’s I. The cross-area response-shape comparison used state-level rather than LGA-level series and therefore tests cross-area response-shape plausibility rather than operational transfer at the same spatial resolution. Finally, the SHAP analysis summarised marginal response shapes and did not fully decompose feature interactions; interaction-specific XAI methods may provide useful extensions in future work [54].

The most valuable next step follows from the leave-one-LGA-out result: incorporating intervention-coverage data — net distribution, chemoprevention, and health-system access — would directly test whether unobserved control effort drives between-LGA baseline differences. The area-level comparison presented here (‘Spatial transferability to unseen LGAs’) is a first step, and its inverse coverage–incidence association across the four study areas is consistent with that hypothesis; extending the test to the LGA scale at which the model operates remains outstanding, contingent on intervention surveillance at matching spatial resolution, since existing survey data do not resolve to the LGA. This would be consistent with sub-national tailoring work in which rainfall and surveillance data have supported intervention targeting, including seasonal malaria chemoprevention [67]. Prospective evaluation is also essential: monthly alerts should be issued before the next month’s case data are observed, and then compared with subsequent DHIS2 reports and programme decisions. Future versions should also consider socioeconomic and finer-scale habitat covariates where available, because recent vector-risk studies suggest that microclimate, land cover, and deprivation can jointly structure Anopheles hotspots [66].

## Conclusion

We developed and retrospectively evaluated a calibrated, explainable machine-learning early-warning framework for malaria at LGA scale in Ogun State, Nigeria, using routine DHIS2 surveillance and Earth-observation covariates, with a cross-area comparison of environmental response shapes in three further states. On point accuracy the framework was statistically indistinguishable from a well-specified per-LGA ARIMA benchmark (Diebold–Mariano p > 0.31). Its main contribution lies in calibrated exceedance probabilities (interval coverage restored from 61.3% to 93.2%; Brier skill score 0.29 over a seasonal climatology), explainable environmental associations, and decision-support alerting. SHAP and GAM analyses identified biologically plausible, non-linear associations, and the vegetation response was more consistent across ecological zones (pairwise shape correlation r = 0.66–0.94) than rainfall or temperature. Leave-one-LGA-out validation showed the limits of spatial transfer, consistent with unmeasured intervention coverage and health-system differences. Among the relatively few frameworks to combine calibrated probabilistic alerting, cross-zone explainable response analysis, and transparent classical benchmarking on routine data at this scale, it is offered as a reproducible template rather than a finished tool: future work should add intervention-coverage data and, above all, prospective validation, with local recalibration before use elsewhere.

## Data Availability

The minimal data set and accompanying analysis code are available at Zenodo via https://doi.org/10.5281/zenodo.24587972. The deposit contains the monthly confirmed malaria case panel for the 20 Local Government Areas of Ogun State covering January 2014 to December 2020, the extracted Earth-observation covariates, the engineered feature panel, and the notebooks and modules used to produce the figures, tables and reported values in the manuscript. Earth-observation inputs are publicly available products accessed through Google Earth Engine product identifiers and the access date are listed in S3 Table. Demographic and Health Survey microdata, used only to derive insecticide-treated net coverage estimates, are not included in the deposit because the DHS Program's terms of use prohibit redistribution by third parties. These files are freely available to any registered user at https://dhsprogram.com/data/, and the area-level coverage estimates derived from them, which are what the analysis uses are included in the deposit.

## Acknowledgments

The authors thank the Ogun State Ministry of Health for access to the routine DHIS2 malaria surveillance data, and the National Centre for Remote Sensing, Jos, for institutional support.

## Supporting information

**S1 Text.** Standard model specifications and evaluation metrics (Eq S1–S13): lag, cumulative-rainfall and seasonal-encoding terms; mean absolute error, root-mean-square error, mean absolute percentage error and coefficient of determination; Moran’s I; the ARIMA(1,1,1) benchmark; the Diebold–Mariano statistic with the Harvey–Leybourne–Newbold correction; the additive SHAP decomposition; and the generalised additive model.

**S1 Table.** Five-model comparison. Cross-validated performance of the ridge, random-forest, GAM, LightGBM, and XGBoost models for both tracks.

**S2 Table.** Validation detail, prediction-interval coverage at the 80%, 90% and 95% nominal levels, software environment, exceedance-probability skill, and the alert-tier distribution over held-out points.

**S3 Table.** Earth-observation product identifiers and Google Earth Engine access date.

**S4 Table.** Full operational alert output for all 20 Local Government Areas, December 2020. **S5 Table.** Insecticide-treated-net coverage for the four study areas from the 2013 Nigeria Demographic and Health Survey [59]: household ITN ownership, population access, use, use-among-access, and indoor residual spraying, with survey cluster counts and 95% confidence intervals (cluster-robust for ownership, use, and IRS; cluster bootstrap for access).

**S6 Table.** Distribution of 2013 Nigeria Demographic and Health Survey clusters across the twenty Ogun State Local Government Areas, showing that intervention coverage cannot be resolved at the LGA scale.

**S7 Table.** Feature sets for the two modelling tracks. Track 1 (environmental, interpretation) comprises the environmental covariates and their derived features; Track 2 (operational) adds the two autoregressive incidence terms (t−1 and t−12). Lists the exact features entering each track.

**S8 Table.** Negative-binomial regression of monthly confirmed malaria cases on environmental covariates. Counts were modelled with a log-population offset; the dispersion parameter was estimated by maximum likelihood (α = 0.283); standard errors were clustered by Local Government Area (20 clusters, 1,620 LGA-months). Quadratic terms for vegetation greenness, topographic wetness, and surface-water occurrence were mean-centred before squaring; the incidence rate ratios shown for these squared terms are curvature coefficients and are not standalone rate ratios. Reports coefficients, cluster-robust standard errors, incidence rate ratios with 95% confidence intervals, and joint Wald tests per driver. Autoregressive incidence terms were excluded.

**S1 Fig.** Retrospective one-month-ahead forecast for July 2018. Predicted malaria incidence per 1,000 by Local Government Area, with calibrated alert tiers (solid outline, Alert; dashed, Warning).

**S2 Fig.** Retrospective one-month-ahead forecast for November 2018. Predicted malaria incidence per 1,000 by Local Government Area, with calibrated alert tiers (solid outline, Alert; dashed, Warning).

**S3 Fig.** Retrospective one-month-ahead forecast for November 2019. Predicted malaria incidence per 1,000 by Local Government Area, with calibrated alert tiers (solid outline, Alert; dashed, Warning).

**S4 Fig.** Retrospective one-month-ahead forecast for July 2020. Predicted malaria incidence per 1,000 by Local Government Area, with calibrated alert tiers (solid outline, Alert; dashed, Warning).

**S5 Fig.** Retrospective one-month-ahead forecast for November 2020. Predicted malaria incidence per 1,000 by Local Government Area, with calibrated alert tiers (solid outline, Alert; dashed, Warning).

**S6 Fig.** Illustrative comparison of the leakage-free retrospective forecast against observed incidence for July 2018, a peak-transmission month. Observed incidence per 1,000 by Local Government Area (left) and the corresponding one-month-ahead forecast from the model retrained on data before July 2018 (right), on a shared colour scale.

